# Men are not spared: hypothyroidism and osteoporosis in Werner syndrome

**DOI:** 10.64898/2026.12.07.26369792

**Authors:** Kazuto Aono, Yukari Maeda, Hisaya Kato, Hiyori Kaneko, Koharu Sakai, Kento Minami, Shinichiro Funayama, Riku Todoroki, Yasutaka Suzuki, Shunya Tamura, Yusuke Yagyu, Tetta Sato, Makoto Miyabayashi, Ayano Yamaguchi, Naoya Teramoto, Kana Ide, Shintaro Ide, Takumi Kitamoto, Yasuo Ouchi, Junko Oshima, Mayumi Shoji, Masaya Koshizaka, Koutaro Yokote, Yoshiro Maezawa

## Abstract

**Introduction:** In the general population, hypothyroidism and osteoporosis are more common in women than in men, and osteoporosis screening is recommended mainly for women. Whether men with Werner syndrome (WS), a progeroid syndrome caused by pathogenic variants in the *WRN* gene, are affected by these disorders as frequently as women is unknown.

**Methods:** We retrospectively examined thyroid function in 24 patients (13 men, 11 women) and bone mineral density (BMD) measured by dual-energy X-ray absorptiometry in 25 patients (14 men, 11 women) in the Werner Syndrome Registry at Chiba University Hospital, Japan, and compared them between the sexes, using Z-scores to compare BMD with that of age- and sex-matched controls. The prevalences of hypothyroidism and osteoporosis in men with WS and the women-to-men ratios were also compared with published data from the general Japanese population.

**Results:** Hypothyroidism was present in 8 of 13 men with WS (62%) and 7 of 11 women with WS (64%), whereas hypothyroidism was present in 3.5% and 8.8% of men and women, respectively, among Japanese health checkup participants. Thyroid autoantibodies were negative in 10 of 11 patients with hypothyroidism who were tested. Osteoporosis was present in 7 of 14 men with WS (50%) and 8 of 11 women with WS (73%), whereas osteoporosis was present in 4.7% and 24.4% of men and women, respectively, in a Japanese population-based cohort. The women-to-men ratio was significantly smaller in WS than in the general population for hypothyroidism (1.03 vs 2.52; *P* = 0.019) and osteoporosis (1.45 vs 5.19; *P* <0.001). Neither the frequencies of these disorders nor Z-scores differed significantly between men and women with WS.

**Discussion:** Men with WS were not spared from hypothyroidism and osteoporosis; both disorders were far more frequent in WS than in the general population, not only in women but even more markedly in men. Antibody-negative hypothyroidism and BMD deficits relative to age- and sex-matched peers in both sexes suggest that aging caused by the loss of WRN function adds a sex-independent component to these disorders. Men with WS need screening for both disorders as much as women do.

## 1 Introduction

Werner syndrome (WS) is an autosomal recessive progeroid syndrome caused by pathogenic variants in the *WRN* gene, which encodes a RecQ family DNA helicase (1,2). Patients with WS develop diverse signs of aging that begin in adolescence, such as graying of hair, cataracts, skin atrophy, diabetes, atherosclerosis, and malignant tumors (2–4). Because these age-related disorders develop at younger ages than in the general population, WS has been studied as a model of human aging (2,5). Patients with WS and heterozygous carriers of pathogenic *WRN* variants are unusually prevalent in Japan (6), and the mean age at death of Japanese patients who died between 2011 and 2020 was 59 years (7).

In the general population, hypothyroidism and osteoporosis are more prevalent in women than in men. The prevalence of subclinical hypothyroidism increases with age and is higher in women than in men (8). Chronic thyroiditis is the most common cause of primary hypothyroidism in adults (9), and thyroid autoantibodies are more prevalent in women and in older people (10). Osteoporosis is also more prevalent in women than in men in the general Japanese population (11); menopause and estrogen deficiency are well-known risk factors for osteoporosis in women, and peak bone mass is greater in men than in women (12).

Endocrine and metabolic disorders, including diabetes, hypogonadism, hyperlipidemia, and thyroid dysfunction, are common in WS (5). Studies of thyroid disease in WS have mainly focused on malignancy (13,14); thyroid dysfunction has been reported only in a review of published cases, which found it in 15% of patients (5), and in a case report of Hashimoto’s thyroiditis (15). Osteoporosis has been reported in 41% to more than 60% of patients with WS (5,16). In 10 patients with WS at our hospital, osteoporosis assessed by dual-energy X-ray absorptiometry (DXA) was more frequent at the femoral neck than at the lumbar spine (16,17). Sex differences have been reported in the clinical presentation of WS: at diagnosis, men were more likely than women to have all six cardinal signs (progeroid changes of the hair, bilateral cataracts, skin changes and intractable skin ulcers, soft-tissue calcification, a birdlike face, and an abnormal voice) (18), and vertebral deformities were more frequent in men than in women (19). However, to our knowledge, sex differences in thyroid function and in bone mineral density (BMD) have not been examined in WS.

Examining sex differences in WS may clarify the mechanisms of these disorders. In the general population, their predominance in women is attributed to sex-dependent factors, namely thyroid autoimmunity and estrogen loss at menopause (9,10,12). Because WS is caused by a single gene defect and its age-related disorders develop at younger ages than in the general population, comparing men and women with WS may show whether aging caused by the loss of WRN function contributes to these disorders independently of sex-dependent factors. Sex differences are also clinically relevant because osteoporosis screening is recommended for older and postmenopausal women, whereas the evidence for screening men is insufficient (20); men with WS may therefore be overlooked. In this study, we compared the prevalences of hypothyroidism and osteoporosis in men with WS and the women-to-men ratios of these disorders with those in the general Japanese population, and compared thyroid function, thyroid autoantibodies, and BMD between men and women with WS enrolled in the Werner Syndrome Registry at our hospital (4,21).

## 2 Methods

### 2.1 Study design and patients

This retrospective study included patients with WS who were followed at Chiba University Hospital and enrolled in the Werner Syndrome Registry (4,21). The registry enrolls patients with a confirmed diagnosis of WS based on the Japanese diagnostic criteria (3). The study complied with the Declaration of Helsinki and was approved by the Ethics Board of Chiba University on July 27, 2016 (approval number 278). The registry was registered in the University Hospital Medical Information Network (UMIN) Clinical Trials Registry on November 3, 2017 (UMIN000029812; https://center6.umin.ac.jp/cgi-open-bin/ctr_e/ctr_view.cgi?recptno=R000034058). Written informed consent was obtained from all patients before registration.

Of the registered patients, thyroid function data were available for 27 and BMD data measured by DXA were available for 26. One patient was excluded from all analyses to protect patient privacy. Two patients with papillary thyroid carcinoma were also excluded from the thyroid analyses because the tumor and its treatment could affect thyroid function. Thus, 24 patients (13 men and 11 women) were included in the thyroid analyses, and 25 patients (14 men and 11 women) were included in the BMD analyses. Sex was obtained from the medical records. DXA results of six of these patients were included in a previous report of 10 patients with WS (17).

### 2.2 Thyroid function

Serum thyroid-stimulating hormone (TSH), free thyroxine (FT4), and free triiodothyronine (FT3) were measured at the clinical laboratory of Chiba University Hospital. The reference ranges were 0.35–4.94 µIU/mL for TSH, 0.70–1.48 ng/dL for FT4, and 1.68–3.67 pg/mL for FT3. For patients with hypothyroidism, we used the values and age at onset, before any levothyroxine replacement; for euthyroid patients, we used those at the last confirmation of thyroid function. Subclinical hypothyroidism was defined as TSH >4.5 µIU/mL with FT4 within the reference range (22), and overt hypothyroidism was defined as FT4 below the reference range with elevated TSH. Patients who were receiving levothyroxine but whose thyroid function data before replacement were unavailable were classified as having treated hypothyroidism of unknown type. Patients with TSH ≤4.5 µIU/mL and FT4 within the reference range who were not receiving levothyroxine were classified as euthyroid.

Results of anti-thyroglobulin and anti-thyroid peroxidase antibody tests, the most recent levothyroxine dose, and thyroid ultrasonographic findings were obtained from the medical records. Patients with a positive result for either antibody were classified as antibody positive. Ultrasonographic findings were classified from the descriptions in the medical records as nodules or cysts, heterogeneous echotexture, or no abnormality; atrophy was also noted when described. For two women who were receiving levothyroxine prescribed at other hospitals and whose age at onset was unknown, the earliest age at which levothyroxine use was documented in the medical records was used as the latest possible age at onset. Table 1 also shows age at the last registry follow-up.

**Table 1.** Characteristics of patients with Werner syndrome by sex.

|  | Men | Women | *P* | Age-adjusted *P* |
|---|---|---|---|---|
| **Thyroid analysis** |  |  |  |  |
| Patients, n | 13 | 11 |  |  |
| Age at last registry follow-up, years | 49.6 ± 7.1 | 52.1 ± 8.6 | 0.46 |  |
| Age at onset of hypothyroidism, years (men n = 8, women n = 5) | 49.0 ± 3.4 | 54.6 ± 10.8 | 0.32 |  |
| Hypothyroidism | 8 (61.5) | 7 (63.6) | 1.00 | 0.87 |
| Subclinical | 6 (46.2) | 2 (18.2) | 0.21 | 0.15 |
| Overt | 0 (0.0) | 3 (27.3) | 0.082 | — |
| Treated, type unknown | 2 (15.4) | 2 (18.2) | 1.00 | 0.91 |
| TSH, µIU/mL (men n = 11, women n = 9) | 5.63 [3.23–10.08] | 5.27 [4.03–9.53] | 0.88 | 0.48 |
| FT3, pg/mL (men n = 9, women n = 7) | 2.68 ± 0.56 | 2.74 ± 0.57 | 0.86 | 0.31 |
| FT4, ng/dL (men n = 11, women n = 9) | 0.85 ± 0.16 | 0.84 ± 0.15 | 0.93 | 0.47 |
|  | Men | Women | *P* | Age-adjusted *P* |
| Anti-Tg/TPO antibody positive, hypothyroid patients tested | 0/6 | 1/5 | 0.45 | — |
| Levothyroxine treatment | 6 (46.2) | 4 (36.4) | 0.70 | 0.31 |
| Levothyroxine dose, µg/day (men n = 6, women n = 4) | 58.3 ± 34.2 | 29.7 ± 20.0 | 0.13 | 0.21 |
| Thyroid nodules or cysts on ultrasonography, patients with described findings | 5/7 | 4/4 | 0.49 | — |
| **Bone mineral density analysis** |  |  |  |  |
| Patients, n | 14 | 11 |  |  |
| Age at DXA, years | 46.5 ± 5.7 | 49.5 ± 7.2 | 0.28 |  |
| Lumbar spine |  |  |  |  |
| BMD, % of YAM | 84.2 ± 11.8 | 81.3 ± 12.1 | 0.55 | 0.81 |
| T-score | −1.3 ± 1.0 | −1.6 ± 1.2 | 0.50 | 0.78 |
| Z-score | −0.8 ± 0.8 | −0.7 ± 0.8 | 0.86 | — |
| Z-score ≤ −2.0 | 0 (0.0) | 1 (9.1) | 0.44 | — |
| Femoral neck (men n = 13) |  |  |  |  |
| BMD, % of YAM | 70.2 ± 10.8 | 62.8 ± 10.3 | 0.10 | 0.17 |
| T-score | −2.0 ± 0.7 | −2.7 ± 0.7 | 0.035 | 0.062 |
| Z-score | −1.6 ± 0.8 | −2.0 ± 0.7 | 0.23 | — |
| Z-score ≤ −2.0 | 3 (23.1) | 4 (36.4) | 0.66 | — |
| Osteoporosis |  |  |  |  |
| BMD criteria | 7 (50.0) | 8 (72.7) | 0.41 | 0.39 |
| BMD criteria or medication | 10 (71.4) | 10 (90.9) | 0.34 | 0.30 |
| Anti-osteoporosis medication | 5 (35.7) | 6 (54.5) | 0.43 | 0.41 |

Values are mean ± SD, median [interquartile range], n (%), or n/N. —, not calculated (Z-scores are age-matched) or not estimable (no patient or all patients of one sex had the condition). Tg, thyroglobulin; TPO, thyroid peroxidase.

### 2.3 Bone mineral density

BMD of the lumbar spine (L2–L4) and femoral neck was measured by DXA (Horizon A; Hologic, Marlborough, MA, USA) between 2012 and 2022 and was expressed as a percentage of the young adult mean (YAM), T-score, and Z-score. When more than one measurement was available, we used the measurement closest to the initial registry enrollment. Femoral neck BMD was unavailable for one man who had undergone bilateral hip arthroplasty; this patient was classified using lumbar spine BMD alone.

Osteoporosis was defined as BMD ≤70% of the YAM or a T-score ≤−2.5 at the lumbar spine or femoral neck, according to the BMD criteria of the 2012 Japanese diagnostic criteria (23). We also examined osteoporosis defined as meeting the BMD criteria or receiving anti-osteoporosis medication during follow-up (bisphosphonates, active vitamin D3 analogs, or a selective estrogen receptor modulator) according to the medical records.

Because 15 of the 25 patients were younger than 50 years at the time of DXA, we also evaluated Z-scores. Z-scores are preferred to T-scores for men younger than 50 years and premenopausal women, and a Z-score ≤−2.0 is defined as below the expected range for age (24).

### 2.4 Statistical analysis

Data are presented as mean ± standard deviation (SD), median [interquartile range] for TSH, or number (%), and 95% confidence intervals (CIs) for proportions were calculated using the Wilson score method. Continuous variables were compared using Welch’s *t*-test, except for TSH, which was compared using the Mann–Whitney *U* test because of its skewed distribution. Proportions were compared using Fisher’s exact test. The women-to-men prevalence ratios of hypothyroidism and of osteoporosis defined by the BMD criteria and their 95% CIs were calculated on the logarithmic scale and compared with those of hypothyroidism in a Japanese health checkup population (25) and of osteoporosis by the World Health Organization (WHO) criteria at the lumbar spine or femoral neck in a Japanese population-based cohort (11), using a *z*-test for the difference between the two log-transformed ratios, with standard errors calculated from the numbers of patients in each population; for the cohort, these numbers were derived from the reported prevalences and numbers of participants. The cumulative incidence of hypothyroidism by age was estimated using the Kaplan–Meier method, with euthyroid patients censored at the last confirmation of thyroid function, and was compared between the sexes using the log-rank test. Age at onset was compared between patients with subclinical and overt hypothyroidism. Z-scores at the lumbar spine and femoral neck were compared within patients using the Wilcoxon signed-rank test in each sex. Associations of TSH, FT4, and Z-scores with age were examined using simple linear regression in each sex. Variables were also compared between the sexes with adjustment for age (age at the last registry follow-up for thyroid status and levothyroxine and age at measurement for the other variables), using multiple linear regression for continuous variables (with TSH log-transformed) and logistic regression with the likelihood ratio test for categorical variables. A two-sided *P* <0.05 was considered statistically significant. Because the analyses were exploratory, *P* values were not adjusted for multiple comparisons. Analyses were performed using Python 3.11.16 with SciPy 1.17.1 (26) and statsmodels 0.15.0.

Statistical analyses and figures were produced using Python code that was written and run with the assistance of a generative artificial intelligence (AI) tool (Claude Opus 5.5 (Anthropic)); all results were verified by the authors against the source data.

## 3 Results

### 3.1 Thyroid function

The mean age at the last registry follow-up was 49.6 ± 7.1 years in men and 52.1 ± 8.6 years in women (Table 1). Hypothyroidism was observed in 8 of the 13 men (62%; 95% CI, 36– 82%) as well as in 7 of the 11 women (64%; 95% CI, 35–85%), and its frequency did not differ significantly between the sexes (Figure 1A; Table 1). In a Japanese health checkup population with mean ages of 51.8 ± 9.8 years in men and 50.9 ± 8.4 years in women, overt or subclinical hypothyroidism was present in 3.5% and 8.8% of men and women, respectively (Figure 1A) (25). The women-to-men prevalence ratio of hypothyroidism in patients with WS was significantly smaller than that in this population (1.03 vs 2.52; *P* = 0.019) (Figure 1B).

**Figure 1.**
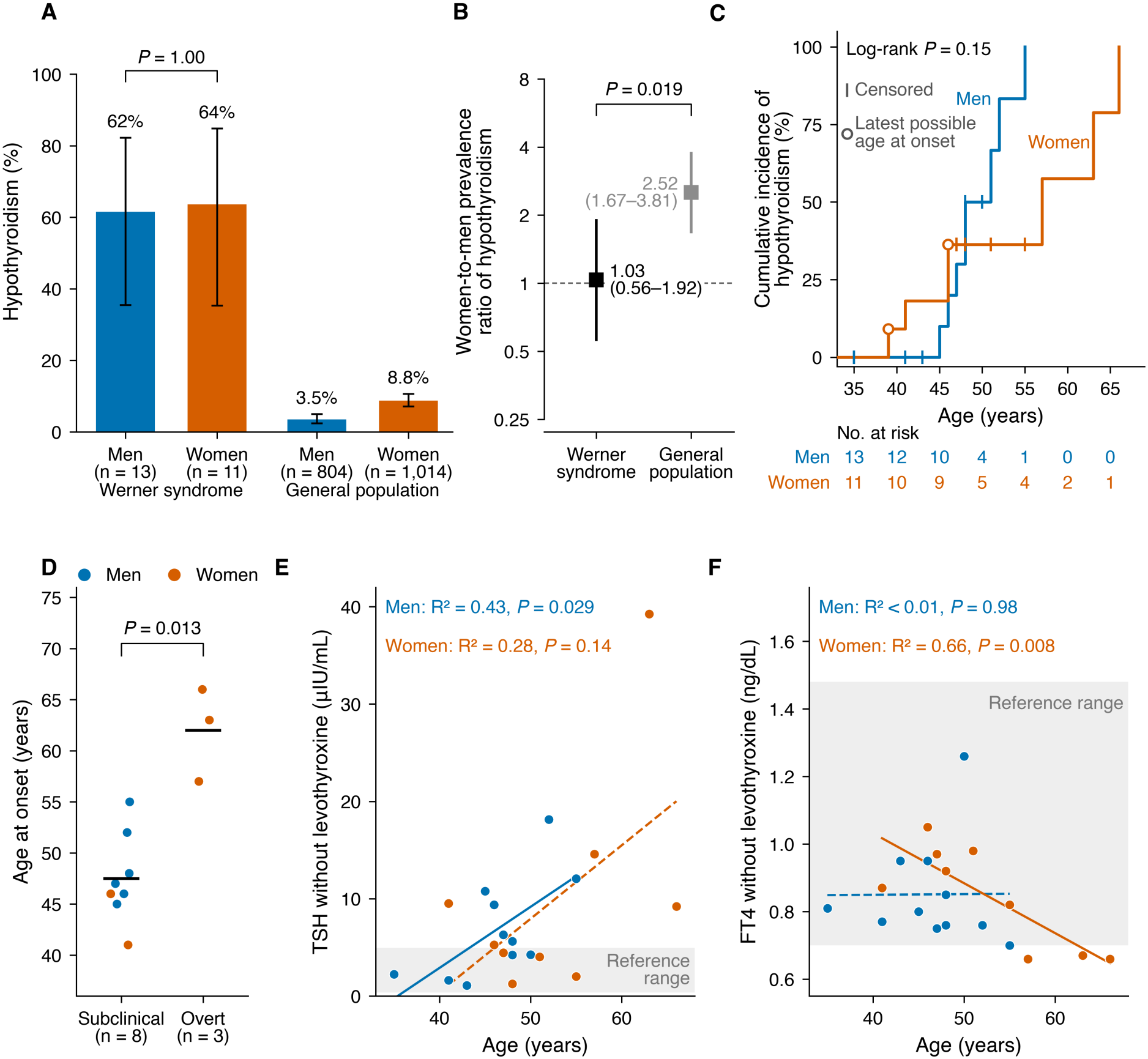
Hypothyroidism and thyroid function in patients with Werner syndrome. **(A)** Prevalence of hypothyroidism in men and women with Werner syndrome and among Japanese health checkup participants (25). Error bars indicate 95% CIs. **(B)** Women-to-men prevalence ratio of hypothyroidism. Squares and vertical lines indicate ratios and 95% CIs, and the dashed line indicates a ratio of 1. **(C)** Kaplan–Meier curve of cumulative incidence of hypothyroidism by age. **(D)** Age at onset of subclinical and overt hypothyroidism. Horizontal bars indicate means. **(E, F)** TSH (E) and FT4 (F) versus age in patients with available values (11 men and 9 women). Lines indicate linear regression for each sex (solid, *P* <0.05; dashed, *P* ≥0.05).

Only women had overt hypothyroidism at onset, and the proportion of patients receiving levothyroxine did not differ significantly between the sexes (Table 1; Supplementary Figure 1A). The levothyroxine dose tended to be higher in men than in women, but the difference was not significant (Table 1; Supplementary Figure 1B). None of these variables differed significantly between the sexes after adjustment for age (Table 1). The cumulative incidence of hypothyroidism did not differ significantly between men and women (Figure 1C). Patients with overt hypothyroidism were significantly older at onset than those with subclinical hypothyroidism (Figure 1D). TSH measured without levothyroxine was significantly and positively associated with age in men and tended to be positively associated with age in women (Figure 1E). FT4 measured without levothyroxine was significantly and negatively associated with age in women but not in men (Figure 1F).

Anti-thyroglobulin or anti-thyroid peroxidase antibodies were positive in 1 of the 11 hypothyroid patients tested (Table 1). Of the 11 patients whose thyroid ultrasonographic findings were described, 9 had nodules or cysts (Table 1), 1 had heterogeneous echotexture, and 1 had no abnormality; marked atrophy was described in one woman with antibody-negative overt hypothyroidism.

### 3.2 Bone mineral density

The mean age at DXA was 46.5 ± 5.7 years in men and 49.5 ± 7.2 years in women (Table 1). Osteoporosis was observed in men as well as in women, and its prevalence did not differ significantly between the sexes, whether it was defined by the BMD criteria (Figure 2A) or by the BMD criteria or anti-osteoporosis medication (Table 1). Osteoporosis was present in 7 of the 14 men (50%; 95% CI, 27–73%) and in 8 of the 11 women (73%; 95% CI, 43–90%), whereas osteoporosis was present in 4.7% and 24.4% of men and women, respectively, in a Japanese population-based cohort with mean ages of 65.1 ± 13.3 years in men and 64.9 ± 12.4 years in women (Figure 2A) (11). The women-to-men prevalence ratio of osteoporosis in patients with WS was significantly smaller than that in the cohort (1.45 vs 5.19; *P* <0.001) (Figure 2B). Z-scores did not differ significantly between men and women at either the lumbar spine or the femoral neck (Table 1). BMD expressed as a percentage of the YAM did not differ significantly between the sexes at the lumbar spine and tended to be lower in women at the femoral neck (Figure 2C), where the T-score was significantly lower in women. After adjustment for age at DXA, neither BMD expressed as a percentage of the YAM nor the T-score differed significantly between the sexes at either site (Table 1).

**Figure 2.**
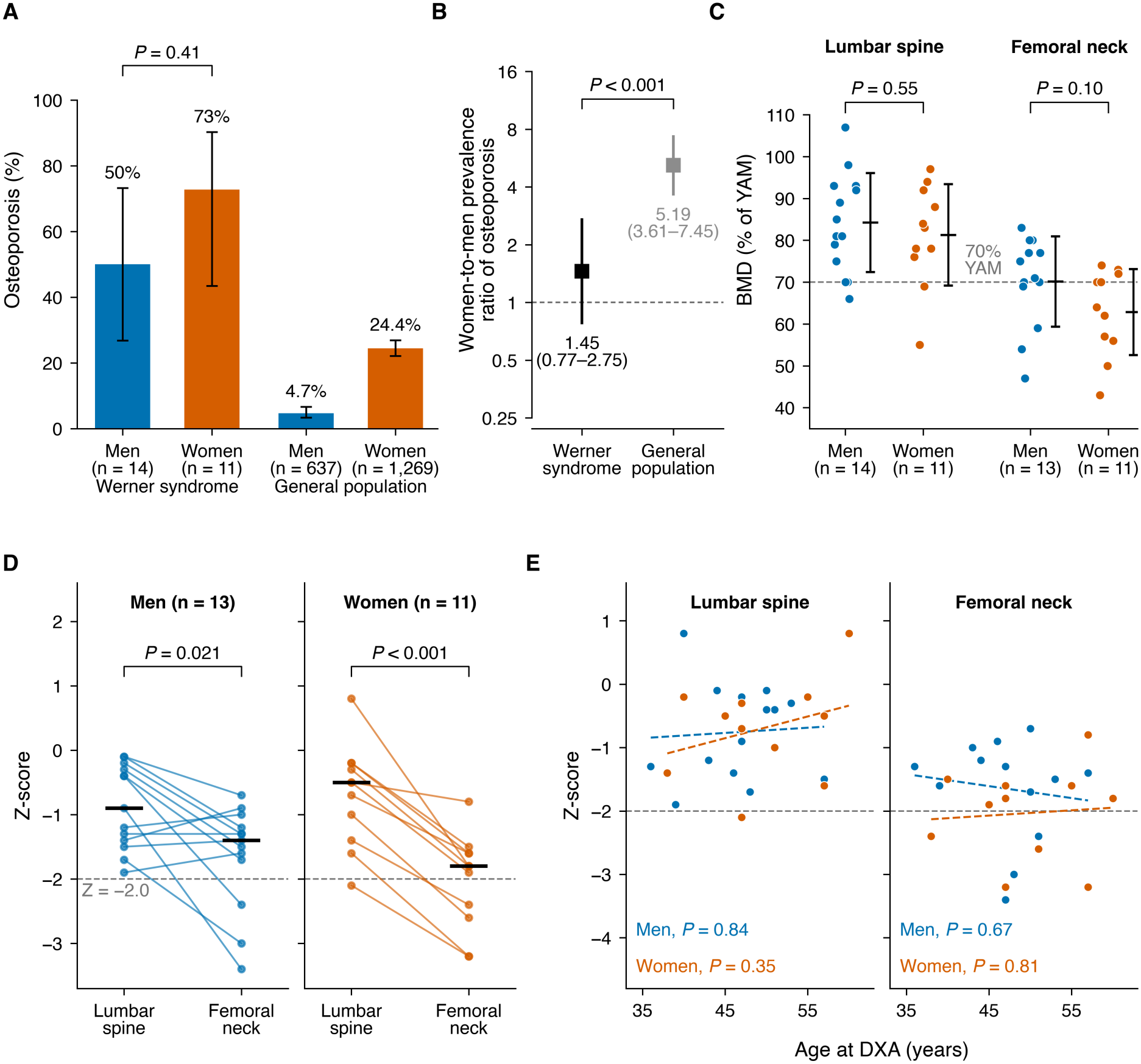
Osteoporosis and bone mineral density in patients with Werner syndrome. **(A)** Prevalence of osteoporosis defined by the Japanese BMD criteria in men and women with Werner syndrome and by the WHO criteria in a Japanese population-based cohort (11). Error bars indicate 95% CIs. **(B)** Women-to-men prevalence ratio of osteoporosis. Squares and vertical lines indicate ratios and 95% CIs, and the dashed line indicates a ratio of 1. **(C)** BMD expressed as a percentage of the YAM. Error bars indicate mean ± SD. **(D)** Z-scores at the lumbar spine and femoral neck. Lines connect values from the same patient, and black bars indicate medians. **(E)** Z-scores versus age at DXA. Colored dashed lines indicate linear regression for each sex.

Z-scores were significantly lower at the femoral neck than at the lumbar spine in both men and women (Figure 2D). A Z-score ≤−2.0 was observed at the femoral neck in 7 of the 24 patients and at the lumbar spine in 1 of the 25 patients (Table 1). Z-scores were not significantly associated with age at either site in men or women (Figure 2E).

## 4 Discussion

In this study, men with WS were not spared from hypothyroidism and osteoporosis, disorders that predominantly affect women in the general population. Hypothyroidism was present in 8 of the 13 men, and osteoporosis was present in 7 of the 14 men. These disorders were also frequent in women, and neither their frequencies nor Z-scores differed significantly between the sexes. Compared with the general population, both disorders were far more frequent in WS not only in women but even more markedly in men; accordingly, the women-to-men ratio was significantly smaller in WS for both hypothyroidism and osteoporosis. These findings suggest that, in WS, accelerated aging processes add a sex-independent component to the sex-dependent mechanisms that make these disorders more common in women in the general population.

In the general population, hypothyroidism is more prevalent in women than in men (8,25), thyroid autoantibodies, which indicate chronic thyroiditis, are also more prevalent in women (10), and antibody-negative hypothyroidism is associated with male sex and older age (9). In WS, hypothyroidism was far more frequent in both men and women than in a Japanese health checkup population of similar age (25), even though we defined subclinical hypothyroidism with a higher TSH threshold (4.5 vs 4.26 µIU/mL). Moreover, it was antibody negative in all of the men tested and in 4 of the 5 women tested. These findings suggest that hypothyroidism in WS develops through a mechanism other than autoimmunity that is shared by men and women, which may explain why it was frequent in men and why its women-to-men ratio was smaller than that in the general population.

Thyroid function in our patients was associated with age in both sexes: TSH measured without levothyroxine was positively associated with age in men, and FT4 measured without levothyroxine was negatively associated with age in women. In the general population, TSH shifts toward higher concentrations with age, and the proportion of individuals with thyroid antibodies among those with elevated TSH decreases with age (27); subclinical hypothyroidism with higher TSH can progress to overt hypothyroidism (28). In our study, only women had overt hypothyroidism at onset, but these women were older at onset than the patients with subclinical hypothyroidism (Figure 1D), whereas all of the men with hypothyroidism developed it before 56 years of age. In addition, 4 of the 6 men with subclinical hypothyroidism, but neither of the 2 women, were subsequently followed on levothyroxine, which could have masked progression to overt hypothyroidism in some of these men. Although the levothyroxine requirement decreases with aging, it increases with the progression of thyroid failure (29). Consistent with progression after the start of treatment, the two oldest men with subclinical hypothyroidism were receiving 100 µg/day, the highest dose among the treated patients (Supplementary Figure 1B). Cells from patients with WS have a reduced proliferative potential (5), and cellular senescence and telomere shortening have been proposed as mechanisms of thyroid aging (30). Marked thyroid atrophy in one woman with antibody-negative overt hypothyroidism is consistent with these mechanisms. We hypothesize that premature senescence of thyroid follicular cells caused by the loss of WRN function leads to antibody-negative hypothyroidism in both men and women with WS. This hypothesis could be tested by evaluating markers of cellular senescence in non-neoplastic thyroid tissue obtained at surgery for thyroid cancer in men and women with WS and by following TSH and FT4 in the registry, in which data are collected annually (4).

Osteoporosis in WS was frequent at much younger ages than in the general population: although patients with WS were 15–19 years younger on average than the participants in a Japanese population-based cohort (11), the prevalence of osteoporosis was higher by 45 percentage points in men (50% vs 4.7%) and by 48 percentage points in women (73% vs 24.4%). The difference between women and men was similar in WS and the cohort (23 and 20 percentage points, respectively), and Z-scores, which compare BMD with that of age- and sex-matched controls, did not differ significantly between the sexes. Thus, WS appears to raise the prevalence of osteoporosis by a similar amount in men and women, on top of the sex difference seen in the general population.

Several features of WS may remove the protection against osteoporosis that men normally have. In the general population, women lose estrogen at menopause, whereas testosterone production in men declines only gradually with age (12). In WS, hypogonadism is observed in 80% of patients (5); plasma gonadotropins are higher than in age- and sex-matched controls, serum testosterone is lower than in age-matched controls (31), and women have premature menopause (18). Because hypogonadism in adults is a well-acknowledged cause of bone loss (12), premature menopause in women with WS advances a loss that healthy women also experience, whereas men with WS may lose the protection that healthy men retain. Consistent with this loss of protection, vertebral deformities were more frequent in men than in women with WS (19). In addition, serum osteocalcin, a marker of bone formation, is low in both men and women with WS (19), and *Wrn* and *Terc* double-knockout mice develop low bone mass because of impaired osteoblast differentiation (32), suggesting that bone formation is impaired regardless of sex. We hypothesize that testosterone in men with WS declines prematurely and relatively rapidly, as estrogen does at menopause, and that this decline, together with impaired bone formation in both sexes, causes bone loss in men comparable to that in women. This hypothesis could be tested by serially measuring serum testosterone, estradiol, and gonadotropins and recording age at menopause, together with BMD and bone turnover markers, in men and women with WS.

Z-scores were lower at the femoral neck than at the lumbar spine in both sexes, consistent with the previously reported femoral predominance of osteoporosis in WS (16,17). Osteoporosis in WS tends to be more severe in the lower extremities, possibly because joint contractures associated with dermal sclerosis and foot ulcers make the bones of the lower limbs susceptible to disuse and inflammatory changes (16), and patients with WS have thin limbs with decreased skeletal muscle mass (33,34). A missense polymorphism of *WRN* is associated with femoral fracture and lower femoral neck BMD in Japanese individuals (16,35). Z-scores were not associated with age, suggesting that the BMD deficit relative to peers did not widen across the age range examined (36–60 years) and may arise earlier in life. Even in the three patients in their 30s, Z-scores were −1.3 or lower at both sites. The lack of a pubertal growth spurt, an early sign of WS (2), may contribute to insufficient acquisition of peak bone mass; in the general population, later puberty is associated with persistently lower BMD into young adulthood (36), and men with histories of delayed puberty have low femoral neck BMD (37). The contribution of disuse could be tested by examining the association of femoral neck BMD with the skeletal muscle mass index, grip strength, and walking speed, which are collected in the registry (4), and the timing of the deficit by serial BMD measurements from the time of diagnosis.

In WS, men were more likely than women to have all six cardinal signs at diagnosis (18), and our results show that men with WS are also frequently affected by hypothyroidism and osteoporosis. Because WS is caused by a single gene defect, comparing sex differences between WS and normal aging may help to distinguish the components of age-related disorders that depend on sex-specific mechanisms from those driven by intrinsic aging in both sexes. Clinically, annual DXA is recommended for patients with WS (38), and our data indicate that men need it as much as women do, although osteoporosis screening in the general population is recommended mainly for women (20). Annual thyroid ultrasonography is recommended for cancer screening in WS (39), and thyroid nodules or cysts were found in 9 of the 11 patients whose ultrasonographic findings were described; measuring TSH and FT4 at the same visits would allow early detection of hypothyroidism, and BMD should be measured at the femoral neck as well as at the lumbar spine in both sexes.

This study has several limitations. First, because WS is rare, we included all eligible patients in the registry without a power calculation, and the study was conducted at a single institution; the statistical power was therefore limited, and moderate sex differences, such as those in the levothyroxine dose, the prevalence of osteoporosis, and femoral neck BMD (Supplementary Figure 1B; Figures 2A, C), cannot be excluded. Second, there was no control group, and comparisons with the general population relied on published data obtained with different definitions and in different age groups. Third, the associations with age were examined cross-sectionally, and longitudinal changes could not be assessed. Finally, the effects of other medications on thyroid function and bone metabolism were not evaluated.

In conclusion, hypothyroidism and osteoporosis, which predominantly affect women in the general population, were frequent in men with WS, and the women-to-men ratios of both disorders were significantly smaller than those in the general population. Hypothyroidism was antibody negative in all of the men tested, and BMD deficits relative to age- and sex-matched peers were observed in both sexes without a significant difference. These findings suggest that aging caused by the loss of WRN function adds a sex-independent component to thyroid and bone disorders, and that men with WS need screening for hypothyroidism and osteoporosis as much as women do.

## Data availability statement

The datasets presented in this article are not readily available because they contain clinical information on patients with a rare disease, and their release could compromise patient privacy. Requests to access the datasets should be directed to the corresponding author.

## Ethics statement

The studies involving human participants were reviewed and approved by the Ethics Board of Chiba University (approval number 278). The patients provided their written informed consent to participate in this study.

## Author contributions

KA: Conceptualization, Data curation, Formal analysis, Investigation, Visualization, Writing – original draft, Funding acquisition. YMaeda: Conceptualization, Data curation, Investigation, Writing – review & editing. HKato: Conceptualization, Formal analysis, Visualization, Writing – original draft, Writing – review & editing, Supervision, Funding acquisition. HKaneko: Data curation, Investigation, Writing – review & editing. KS, KM, SF, RT, YS, ST, YY, TS, MM, AY, NT, KI, SI, TK, YO, JO: Investigation, Writing – review & editing. MS: Data curation, Investigation, Writing – review & editing. MK: Data curation, Investigation, Project administration, Writing – review & editing. KY: Funding acquisition, Supervision, Writing – review & editing. YMaezawa: Conceptualization, Supervision, Writing – review & editing, Funding acquisition.

## Acknowledgments

We thank the patients who participated in the Werner Syndrome Registry. A generative AI tool (Claude Opus 5.5 (Anthropic)) was used to assist with the statistical analyses, preparation of the figures and tables, and editing of the manuscript text. The authors reviewed and edited all content generated with this tool and take full responsibility for the content of this article.

## Generative AI statement

The authors declare that generative AI was used in the creation of this manuscript. Its use is described in the Methods and Acknowledgments sections.

## Supplementary material

The Supplementary Material for this article can be found online.

**Supplementary Figure 1.**
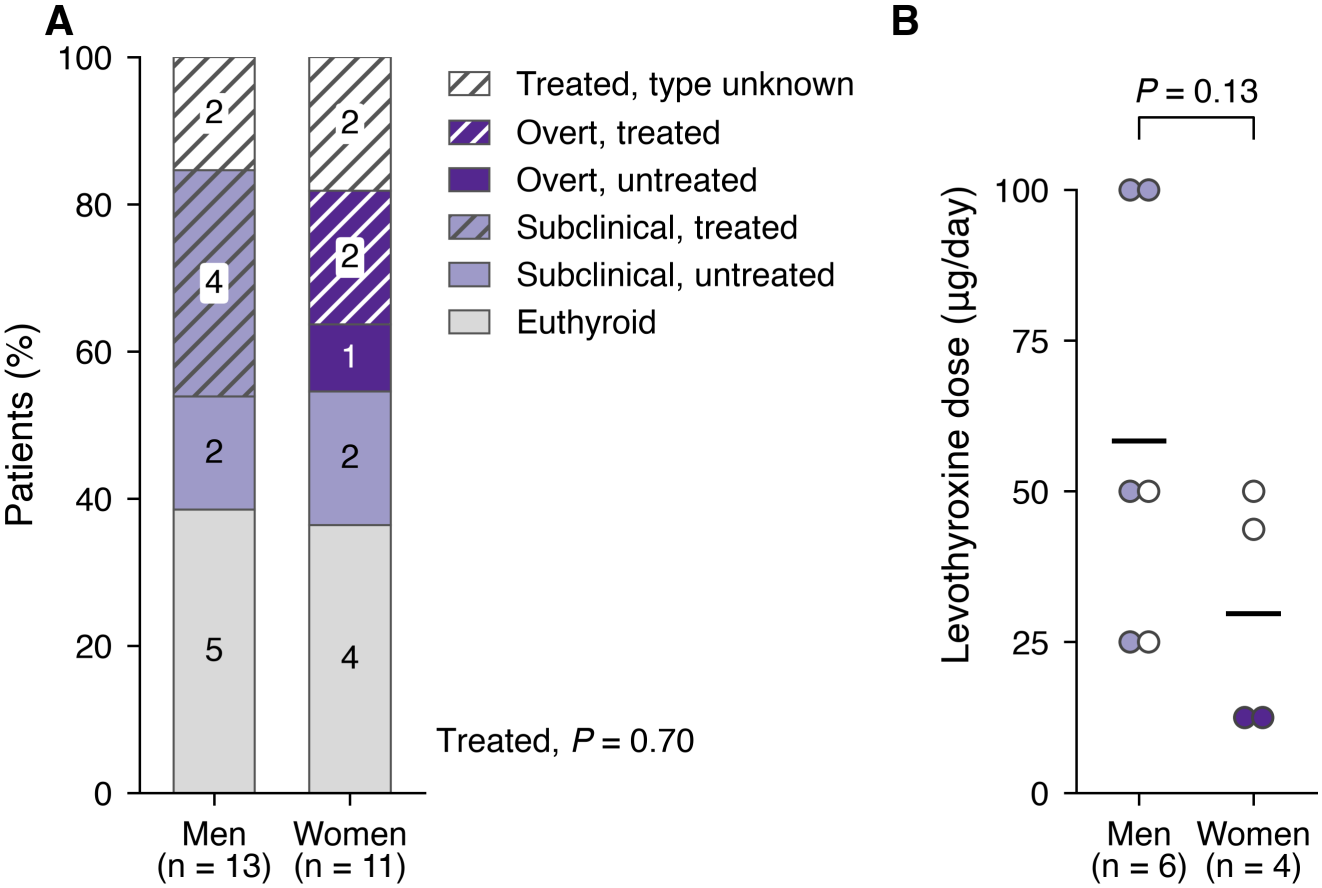
Thyroid status and levothyroxine dose in patients with Werner syndrome. **(A)** Thyroid status by sex. Numbers in the bars indicate patients, and the *P* value is for levothyroxine treatment. **(B)** Levothyroxine dose. Colors indicate thyroid status as in (A), and horizontal bars indicate means.

